# Comparative performance of whole genome sequencing and genomic proximity mapping for clinical analysis of acute myeloid leukemia genomes

**DOI:** 10.64898/2026.11.30.26368892

**Authors:** Olga Sala-Torra, Cecilia C.S. Yeung, David W. Woolston, Maika Malig, Lan Beppu, Stephen M. Eacker, Min Fang, Jerald P. Radich

## Abstract

**Background:** Clinical guidelines use cytogenetic evaluation of acute myeloid leukemia (AML) cases to ascertain patient risk and to select treatment regimens. While traditionally cytogenetic evaluation uses some combination of karyotyping, fluorescence in situ hybridization (FISH), and chromosomal genomic array testing (CGAT), an increasing number of next-generation methods are available to evaluate somatic structural variants (SVs) present in patient genomes. We evaluated two such NGS methods, short-read whole genome sequencing (WGS) and genomic proximity mapping (GPM), benchmarking their performance against current standard-of-care cytogenetics.

**Methods:** We performed WGS and GPM testing on 48 AML patient samples with clinical cytogenetic data. WGS libraries were prepared using 300 ng DNA with a PCR-free library method, sequenced on the Illumina NovaSeq 6000 platform to a median depth of 72.3X, and analyzed using the DRAGEN somatic analysis pipeline v4.3.6 in tumor-only mode. A secondary analysis pipeline with filtering parameters that capture fusion variants affecting genes and regions involved in hematologic malignancies, copy number abnormalities (CNAs) with length at least 0.5 Mbp and with 20% change in read depth, and copy neutral loss of heterozygosity (cnLOH) with size at least 10 Mbp extending to the chromosome end, followed by visual inspection. GPM libraries were generated from 100,000–500,000 cells and sequenced to a median depth of 19X and evaluated on the Curator cloud analysis platform by an analyst blinded to previous findings. Findings of each platform were compared to each other and with clinical cytogenetics findings from the Fred Hutchinson Cancer Center Clinical Cancer Genomics Laboratory.

**Results:** WGS and GPM demonstrated 100% concordance for specific SV biomarkers used by the European Leukemia Network (ELN) and World Health Organization (WHO) guidelines. By comparison, of all SVs detected, WGS corroborated 46/54 SVs detected by GPM, and GPM corroborated 46/47 SVs detected by WGS. GPM had a higher concordance rate with clinical cytogenetic findings, identifying 41 cytogenetics-corroborated variants compared to 37 by WGS. *Post-hoc* manual review found support for one additional concordant variant by GPM and three by WGS, missed due to filter stringency or low coverage. Both platforms identified cytogenetically cryptic rearrangements, specifically an inv(3)(p24.3q26.2) involving the known AML driver gene *MECOM* (*EVI1*) not observed by cytogenetics. Karyotyping was more sensitive to whole chromosome gains/losses and low-level chromosome abnormalities present at < 20%. When considering solely SVs, two discordant ELN risk assignments were identified by GPM and WGS compared with standard-of-care cytogenetics. GPM and WGS were concordant in both assignments.

**Conclusion:** Both NGS platforms evaluated in this study demonstrate the ability to identify SVs used to guide AML patient care. WGS and GPM each represent single, scalable NGS methods for cytogenomic testing, whereas current cytogenomic testing methods require multiple labor-intensive cytogenetic tests. Of these two methods, GPM showed higher concordance with current standard-of-care cytogenetics while increasing resolution for sub-microscopic CNAs and cytogenetically cryptic rearrangements.

## Introduction

Cytogenetics forms the genetic cornerstone of acute myeloid leukemia (AML) diagnostics and patient risk stratification. The National Comprehensive Cancer Network (1) (NCCN) and European Leukemia Network (2) (ELN) share an overlapping set of guidelines that are routinely applied to AML diagnosis which require a combination of karyotype analysis and fluorescence in situ hybridization (FISH) which can be complemented with chromosome genomic array testing (CGAT). These tests collectively assess the presence of structural variants (SVs) that can dramatically affect patient outlook and guide therapeutic course, including the use of precision therapeutics. In part due to the essential role that cytogenetics plays in AML diagnosis (2) (and other blood cancers), cytogenetic laboratories are often taxed to their capacity to meet the needs of hematological oncology testing. In addition, cytogenetics laboratories struggle to fill open positions which require highly skilled and specialized workers (3) to manage the multiple, labor-intensive workstreams required for karyotype, FISH, and CGAT. Alternative methodologies are emerging to help address the challenges of the ever-increasing demand for cytogenetic analysis. Highly scalable next generation sequencing (NGS) methods, capable of interrogating the entire genome, have emerged as a promising alternatives to conventional cytogenetics. Two of these NGS–based methods for detecting structural variants (SVs) are whole-genome sequencing (4) (WGS) and genomic proximity mapping (5) (GPM). Both methods seek to address AML genomic diagnosis at higher resolution than conventional cytogenetics and implementation as part of existing generalized molecular testing workflows.

Standard WGS uses a NGS based short-read approach that interrogates the whole genome with sequence information at variable depths-of-coverage ranging commonly from 30-70x. Higher depth (>100x) is required for reliable detection of somatic variants. Short-read NGS allows for the genome-wide detection of SVs, of which balanced translocations and inversions, both prominent features in AML, are the principal challenge. Translocations and inversions are difficult to detect with short-read sequencing because a 150 bp read must span the variant’s breakpoint to reveal it. This challenge is compounded by the inherent mosaicism accompanying variable tumor burdens and uncertainty introduced when breakpoints map within repetitive sequences. By contrast, identifying copy number abnormalities (CNAs) like deletions and duplications, or other gains and amplifications, is a much simpler problem for WGS, detected as changes in relative depth-of-coverage and minor allele frequency (MAF).

Though GPM also relies on NGS, it utilizes a radically different approach to detect SVs, using chromosome conformation capture (i.e. Hi-C (6)) methods to map ultra-long range sequence contiguity. This method captures the three-dimensional interaction of DNA sequences, interactions which are primarily governed by the distance between the sequences on the linear chromosome. Changes in the expected pattern of interaction between regions juxtaposed to a breakpoint are used to identify SVs instead of the sequence coverage of the breakpoint itself. Because it is not necessary to sequence the chromosomal breakpoints for GPM to identify these abnormalities, breakpoint detection can be performed with only 10-25% of sequencing depth used by WGS.

These NGS-based approaches are reported to deliver higher resolution and more comprehensive findings with potential for a shorter turnaround time than conventional comprehensive cytogenetic testing. Despite these claims, there has been limited direct comparison of WGS and GPM findings in AML cases with available ‘gold-standard’ cytogenetic findings. In this study, we compare WGS and GPM findings in 48 well-annotated diagnostic samples from AML patients. This study highlights the strengths and limitations of two whole genome NGS-based methods to perform clinical cytogenetic analysis.

## Materials and methods

### A. Patient selection

Forty-eight AML specimens were selected from the Fred Hutchinson Cancer Center repository based on consent, adequate specimen availability, cytogenetic results available, and with representative ELN class markers present.

### B. Whole genome sequencing

Genomic DNA was quantified using an Invitrogen Qubit 2.0 Fluorometer (ThermoFisher, Waltham, MA), and 300ng was used to prepare the libraries with the Illumina DNA PCR-Free Prep, Tagmentation and Illumina DNA/RNA UD Indexes, Tagmentation kits (Illumina, San Diego, CA). Once library preparation was completed, libraries were quantified with the KAPA Library Quantification Kit for Illumina (Roche Diagnostics Corporation, Indianapolis, IN) using an Applied Biosystems QuantStudio 5 real-time PCR system (ThermoFisher Scientific, Waltham, MA). We pooled individual libraries at equimolar concentrations and sequenced on an Illumina NovaSeq 6000 (Illumina, Inc, San Diego, CA) across four S4-300 flow cells employing a paired-end, 150-base read-length sequencing configuration. The average output per library was 861.24M read pairs (range: 595M - 1124.8M). Analysis was conducted with DRAGEN Somatic analysis pipeline v4.3.6 in tumor-only mode on BaseSpace (Illumina, San Diego, CA), using the hg38 assembly of the human genome as a reference. The analysis incorporated Systematic noise filters provided by Illumina for single nucleotide variants (SNV SomaticSystematic Noise v2.0.0) and structural variants (SV Systematic Noise Baseline Collection v3.0.0). Finally, we implemented the Nirvana Variant Annotation and *DUX4* rearrangement callers. Illumina Connected Insights was used to filter variants, with parameters based on previously described (7) criteria, modified to more closely approximate clinical cytogenetics criteria as follows: the minimum CNA size threshold was decreased to 0.5Mbp, with minimum change in read-depth of 20%, and the cnLOH was set to a minimum size of 10 Mbp with required extension to the chromosome end. Single nucleotide variants and small indels were not evaluated. Curation of the resulting SV calls, including visual evaluation, were conducted by an analyst with prior knowledge of both cytogenetic and GPM findings with a goal verifying the accuracy of calls on the orthogonal platforms.

### C. Genomic Proximity Mapping

GPM was performed on cryopreserved peripheral blood or bone marrow as previously described (5). In brief, 100,000-500,000 cells were crosslinked using 1% formalin prior to cell lysis. Crosslinked nuclei were immobilized on magnetic beads prior to restriction digestion and end repair with biotinylated nucleotides. Repaired ends undergo proximity ligation and followed by enzymatic reversal of crosslinks. DNA was purified and proximity ligated junctions enriched using streptavidin magnetic beads. A paired-end Illumina-compatible library was generated on the streptavidin beads, adding indexes by PCR. Libraries sequenced on the Illumina NovaSeq X platform with a target depth-of-coverage of 200M read pairs. Sequence data was processed on the CytoTerra Cloud Analysis platform, generating SV and CNA calls using a proprietary ensemble of variant callers. Calls were manually reviewed by an analyst blinded to any prior cytogenetic data. For this study, we only considered variants >500 kb in length and cnLOH events >10Mbp in length and extending through the telomere.

### D. Cytogenetic analyses

Clinical cytogenetic results were obtained from the electronic medical record and deidentified before research use. Karyotype analysis was performed according to standard method using Giemsa staining for banding. Abnormalities were considered clonal if seen in at least two metaphase cells for gains and SVs and in at least three cells for whole-chromosome losses. Fluorescence in situ hybridization (FISH) was performed using locus specific fluorescence labelled probes (Abbott Molecular, Des Plaines, IL and Oxford Gene Technology, Kidlington, UK) to ascertain gain, loss, or rearrangement of specific genes. The cut-off for each probe was established based on signal patterns observed in at least 20 normal individuals without evidence of hematological malignancies. Chromosome genomic array testing (CGAT) was performed using the CytoScanHD array (ThermoFisher, CA), with 2.7 million copy number probes, 750,000 of which were SNP probes. The limit of detection was generally 20% for detecting CNAs of >100Kb and cnLOH of >10Mb.

## Results

### E. Genomic proximity mapping (GPM) and whole genome sequencing (WGS) identify highly concordant structural variants (SVs)

We studied a group of 48 AML patient samples from the Fred Hutchinson Cancer Center Hematopoietic Diseases Repository with 54 confirmed variants from clinical cytogenetics testing, including one complex sideline (5) (Fig. 1A). GPM libraries were sequenced to average depth of 20.6X (range: 7-38X) coverage and a median depth of 19.0X. For WGS, libraries were sequenced to an average depth of 72.3X (range: 50-93X) with a median coverage of 73.5X (Supplementary Table 1).

**Table 1.** Summary of cases of discordant risk. *Based solely on cytogenetic criteria. C: cytogenetics; G: GPM; W: WGS. Green: detected; white: undetected; yellow: detected only after review.

|  |  | **Assay** |  |  | **ELN Risk Category**<sup>\*</sup> |  |  |
| **Case** | **Variant** | **C** | **G** | **W** | **Cytogenetics** | **GPM** | **WGS** |
|---|---|---|---|---|---|---|---|
| 1 | +4 |  |  |  | Intermediate | Adverse | Adverse |
|  | +6 |  |  |  |  |  |  |
|  | +8 |  |  |  |  |  |  |
|  | +12 |  |  |  |  |  |  |
|  | +16 |  |  |  |  |  |  |
|  | t(11;12)(p15.4;p13.33) |  |  |  |  |  |  |
| 35 | add(17)(p13)[2] |  |  |  | Adverse | Intermediate | Intermediate |
|  | del(10)(q24)[2] |  |  |  |  |  |  |
|  | t(10;17)(p10;p10)[5] |  |  |  |  |  |  |

**Fig 1.**
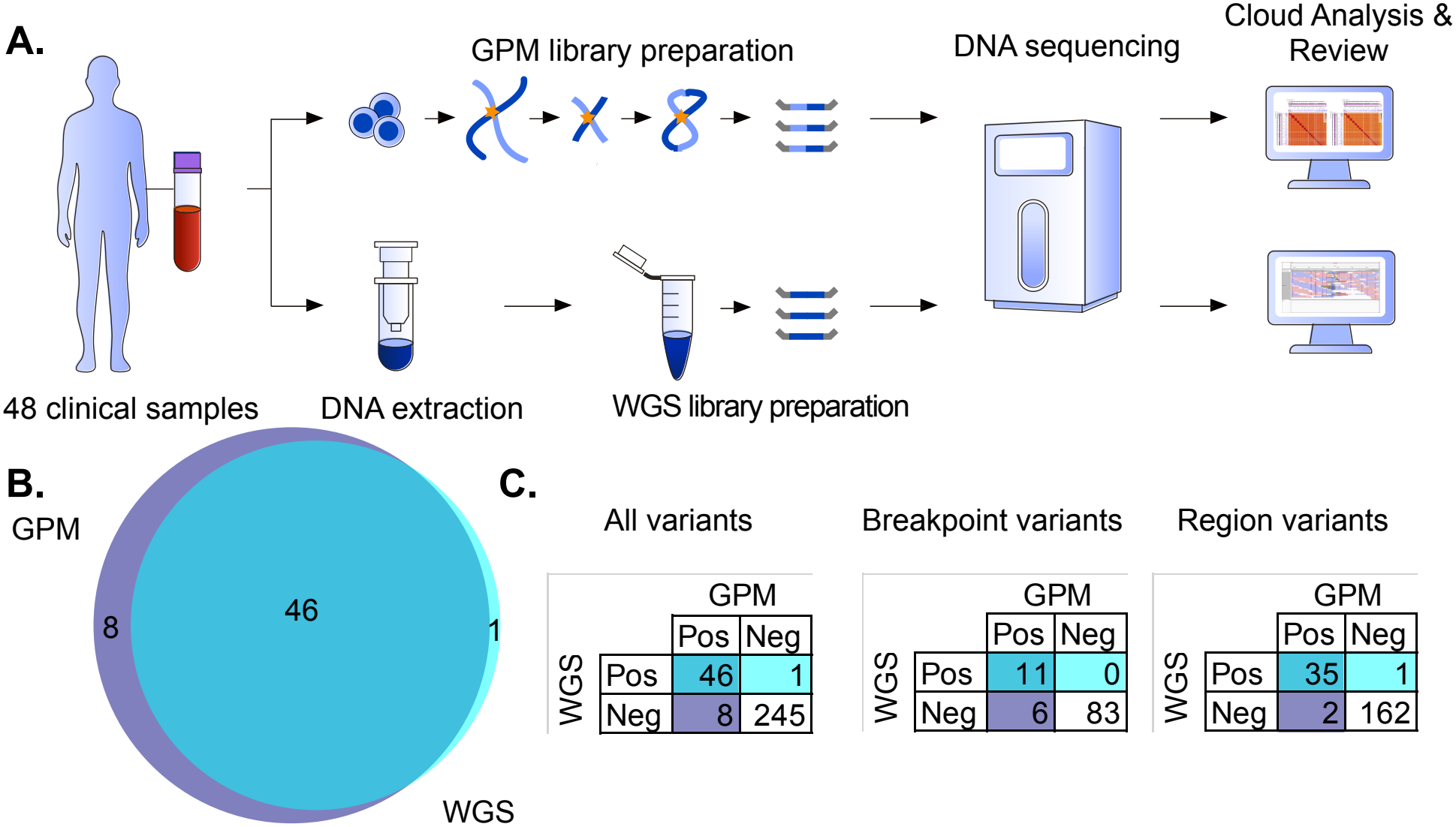
Comparison of workflow and results of GPM and WGS. (A) peripheral blood or bone marrow from 48 AML patients were used as inputs for GPM or WGS library preparation. GPM utilizes intact cells as inputs while WGS uses extracted gDNA. Both library types were sequenced using Illumina short-read sequencing in the 2 x 150 bp configuration and analyzed on their respective cloud-based analytic platforms. (B) A Venn diagram showing the overlap in filtered and curated variant calls from GPM and WGS. (C) Two-by-two tables elaborating the breakdown of shared and discordant findings. Variants are separated into “Breakpoint variants” (translocations, inversions) and “Region variants” (CNAs, cnLOH). Color code corresponds to overlaps shown in Venn diagram in panel (B). Values were tabulated as follows: positive/positive: both platforms demonstrated an equivalent call for a given variant; positive/negative: one platform identified a variant and the other variant did not identify an equivalent variant; negative/negative: for each variant type, neither platform identified a variant in a sample

Both WGS and GPM platforms identified all major classes of SV that are routinely assessed for AML diagnosis via cytogenetic testing. These include rearrangements characterized by specific breakpoints (‘breakpoint variants’; translocations, inversions, and insertions) or changes in copy number or allelic balance across a genomic region (‘region variants’; deletions, amplifications, aneuploidy, cnLOH). Overall, GPM and WGS corroborated 46 SV findings. WGS uniquely detected one SV not observed by GPM whereas GPM identified eight SVs not observed by WGS (Fig. 1B). Of the 48 cases, 19 presented with no SVs detected by either method. The SV calls unique to GPM were mostly breakpoint variants (75%), whereas the only WGS-unique call was a region variant (Fig. 1C).

ELN risk stratification guidelines (2) define two classes of SV: 1) recurrent variants with known impacts on patient risk and 2) SVs that are not classified as either favorable or adverse. Both GPM and WGS mutually corroborated the presence of variants of known clinical importance across the 48 patients in the study (Supplementary Table 2). These variants included translocations like t(8;21)(q22;q22) *RUNX1::RUNX1T1*, t(6;11)(q27;q23) *KMT2A::AFDN*, and t(6;9)(p23;q34) *DEK::NUP214*; inversions like inv(3)(q21q26.2) *GATA2::MECOM*, and inv(16)(p13.1q22) *CBFB::MYH11*; and copy number abnormalities like −7 and del(5q). Differences in variants identified between WGS and GPM fell entirely into the second category, that is SVs that are not classified as favorable or adverse in the ELN guidelines. However, despite not being associated with a specific risk group, the presence of three or more such abnormalities constitutes a complex karyotype and confers adverse risk per ELN guidelines.

**Table 2.** Strengths and limitations of evaluated technologies.

| **Method** | **Strengths** | **Limitations** |
|---|---|---|
| Cytogenetics | Detects all major classes of SVs<br>Detects copy-neutral LOH (requires CGAT)<br>Sensitive to subclones<br>Established clinical interpretability | Low resolution<br>Requires multiple tests<br>Requires viable cell culture<br>Labor intensive |
| Whole Genome Sequencing | High resolution: sensitive to cryptic variants<br>Detects copy-neutral LOH<br>Single-nucleotide variant, ITDs and tandem duplications sensitivity (not evaluated in this study)<br>Single assay<br>Low-input, does not require viable cells<br>Labor efficient | Insensitive to subclones<br>Insensitive to aneuploidy<br>Relatively expensive<br>Limited utility in repetitive sequence regions, cannot detect whole arm translocations |
| Genomic Proximity Mapping | High resolution: sensitive to cryptic variants<br>Detects all major classes of SVs<br>Detects copy-neutral LOH<br>Single assay<br>Low-input, does not require viable cells<br>Labor efficient | Insensitive to subclones<br>Insensitive to aneuploidy |

### F. Evaluation of discordant variant calls between WGS and GPM using clinical cytogenetics

Next, using clinically reported cytogenetics (karyotyping, FISH, and a subset by CGAT per the clinical lab testing algorithm, Figure 2A, see Methods) as orthogonal source of ‘truth’, we compared the results from the WGS and GPM assays. In total, 70 variants were found by at least one test (cytogenetics, GPM, and/or WGS), 37 variants (53%) were detected by all three platforms (Figure 2B). Cytogenetics identified 56/70 variants (80%), while GPM identified 54 variants (77%) and WGS identified 47 variants (67%). Percent positive agreement (PPA) between GPM and cytogenetics was 73% and PPA between WGS and cytogenetics was 66% (Figure 2C). Cytogenetics identified 12/14 instances of ELN-specified variants that were identified by both GPM and WGS (Supplementary Table 2). The instances of an ELN variant not identified by cytogenetics were an inv(3)(p24.3q26.2) involving the *MECOM*(*EVI1*) locus and *TBC1D5*, and a del(5)(q31.3q32) spanning 5.4Mb. The remaining 56 variants detected by at least one platform fall into the category of variants classified as not favorable or adverse. Included in the variant count are complex rearrangements and multiple subclones present in a single case (Case 3, Supplementary Table 2). Cytogenetic analysis provided orthogonal support for 4 of 8 GPM calls not observed by WGS. Of note is that *post-hoc* review of unfiltered WGS data found support for each of these four calls.

**Fig 2.**
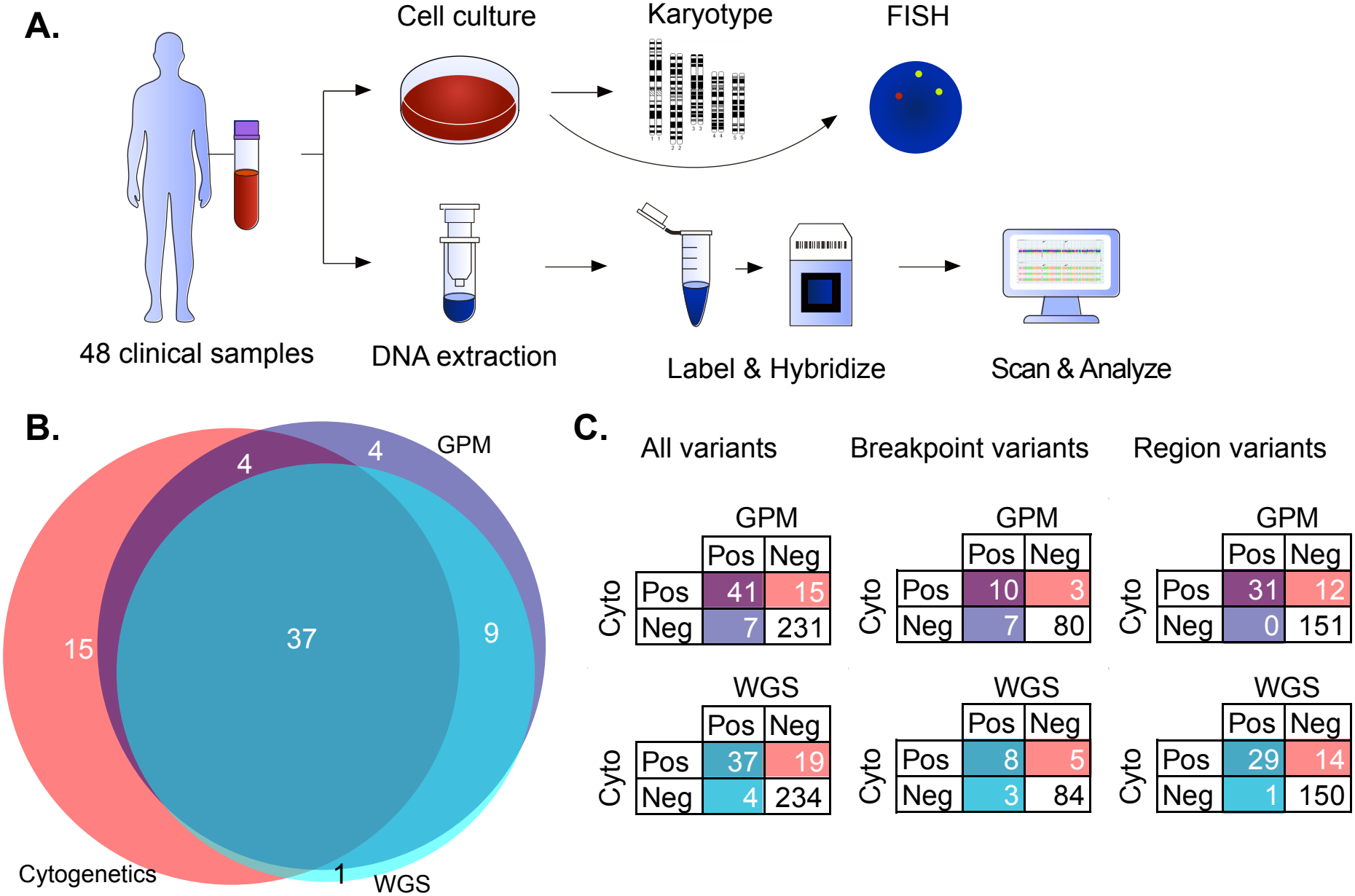
Comparing GPM, WGS, and standard of care cytogenetics. (A) Workflows for cytogenetic tests from the same 48 patients analyzed in Figure 1. Like GPM, Karyotyping and FISH use cell-based inputs while arrays utilized an extractive approach. (B) Venn diagram showing overlaps of variant calls made using cytogenetics, WGS, and GPM. (C) Two-by-two tables elaborating the breakdown of shared and discordant findings. Variants are separated into “Breakpoint variants” (variant types: translocations, inversions) and “Region variants” (variant types: CNAs, cnLOH). Color code corresponds to overlaps shown in Venn diagram in panel (B). Values were tabulated as in Figure 1C. Discrepancies in total between two-by-two results and Venn diagram are the result of ‘not applicable’ calls where only variants >7 Mbp were considered in cases where array testing was not conducted as a part of the cytogenetic work-up.

### G. Variants uniquely identified by single platforms

Each of the three test modalities used in the study uniquely identified variants not observed by the two other testing modalities. One WGS-only variant call was a 13 Mbp deletion (del(16)(q12.1q21), not involving *CBFB*) that had support upon further inspection of GPM data (Figure 3A). Three GPM-only variant calls which included two instances of inv(9)(p13.3p13.1) (Figure 3B), a variant previously observed in acute lymphoblastic leukemia (8). This inversion occurred between regions of high sequence similarity around the paralogous *ANKR18A* and *ANKR18B* genes making it difficult to detect by WGS without specialized callers. This variant is also expected to be submicroscopic being only 3 Mbp, below the resolution of cytogenetics for balanced rearrangements. Additionally, GPM identified a t(11;19)(q24.1;p13.11), not involving *KMT2A*, and not observed by either cytogenetics or WGS. Inspection of reads not passing Illumina’s VCF filters identified reads supporting both inv(9)(p13.3p13.2) and the t(11;19)(q24.1;p13.11) called by GPM only.

**Fig 3.**
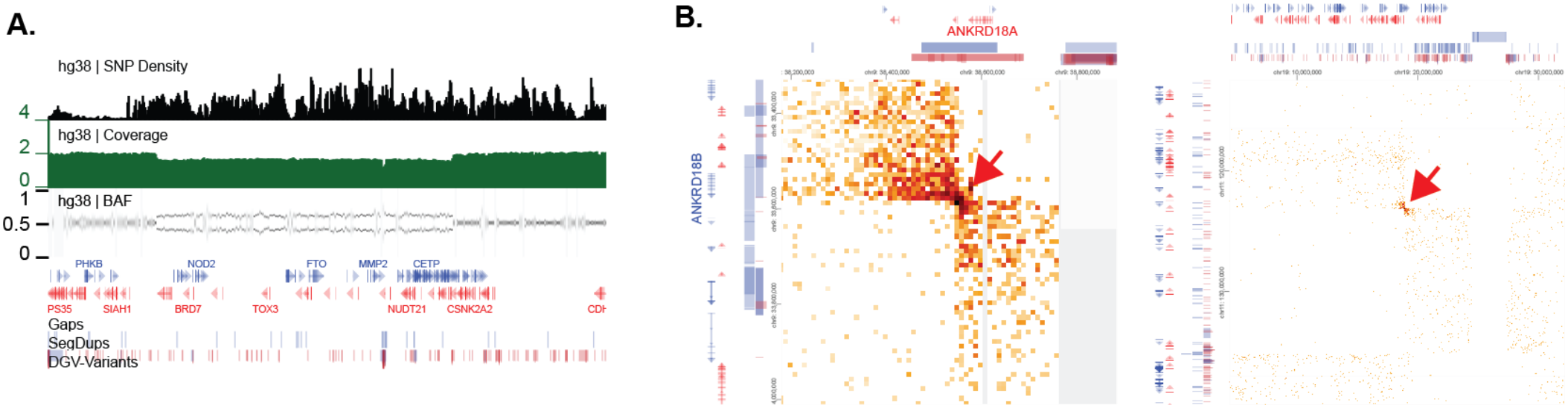
Variants uniquely detected by WGS or GPM. (A) WGS detected a del(16)(q12.1q21)(Case 24) which, after review, is supported by GPM results. WGS demonstrates a clear reduction in coverage and corresponding decrease in minor allele frequency. (B) An inv(9)(p13.3p13.1) (Case 2) and a t(11;19)(q24.1;p13.11) (Case 4) detected by GPM. Characteristic ‘bow-tie’ patterns created on a GPM heatmap can be used to visualize balance rearrangements including inversions and translocations. See (5) for detailed description of data interpretation.

Fifteen variants were only detected by Cytogenetics. Most of the variants identified only by cytogenetics (9/15) were variants of low clonal frequency (2-4 cells, 10-20%). Of these low frequency variants, five variants were whole chromosome gains or losses and the remaining missed low frequency variants are add(17)(p13), del(6)(p23), del(10)(q24), and a highly rearranged subclone. Cytogenetics-only variants present at higher (>20%) fractions included two reciprocal translocations (t(2;19)(q35;p13.3) and t(10;17)(p10;p10)), two +8 gains, a del(7)(q31), and a full genome duplication (tetraploidy). Retrospective review of GPM found support for the t(10;17)(p10;p10) observed by karyotyping that was missed on initial analysis. It is also worth noting that GPM, WGS, and CGAT are all unable to detect tetraploidy resulting from whole genome duplication.

### H. Impact on ELN risk stratification

We evaluated how differences in variant detection by the three platforms would impact patient risk assessment based on the ELN 2022 criteria focusing solely on cytogenetic-scale variants (>7 Mb for CNAs). The differences in variants identified by each of the three platforms did not alter the distribution of risk categories amongst the patients in this cohort. Overall, there was a 4% (2/48) discordance rate in patient risk assessment (Table 1). In both discordant cases, WGS and GPM concurred and cytogenetics differed. One case classified as adverse by cytogenetics is classified as intermediate by both GPM and WGS likely because the abnormalities detected by cytogenetics were subclonal (2/20 cells) and below the limit of detection by WGS and GPM. The second case is classified by cytogenetics as intermediate with hyperdiploidy, but is classified as adverse by GPM and WGS due to the detection of an additional translocation (leading to a *NUP98::KDM5A* fusion).

## Discussion

Structural variants are the most well-established and clinically useful genetic biomarkers for the diagnosis and treatment decision making for AML. The majority of these variants were discovered using cytogenetics and remain routinely diagnosed using the array of cytogenetic methods used in clinical laboratories. In this study, we have compared the performance of two modern genomic technologies, GPM and WGS, with ‘gold-standard’ clinical cytogenetics. To our knowledge, this is the first study to compare WGS and GPM directly to standard-of-care cytogenetic analysis for any disease indication. We conclude that, with minor caveats, that both GPM and WGS provide findings highly similar to cytogenetics (Table 2) with GPM offering results more consistent with current clinical standard of care. However, both whole genome NGS based methods identified variants not observed by conventional cytogenetics, and most of these were breakpoint abnormalities (translocations and inversions). GPM did identify two instances of a recurrent inversion missed by both cytogenetics and WGS. Both WGS and GPM failed to identify some low-level clones that were seen by cytogenetics. This study highlights the strengths and limitations of NGS-based methods to perform clinical cytogenetic analysis.

Following the publication of the first whole genomes for AML (9), the utility of WGS to create a unified genetic diagnosis has been explored by several studies. Washington University has pioneered ‘ChromoSeq,’ a WGS assay that returns a defined set of SV calls as well as relevant SNVs (4). Like results demonstrated in the current study, ChromoSeq successfully identified all recurrent translocation identified by cytogenetics and identified additional variants of known clinical significance not identified by cytogenetics. However, as we describe in the current study, the concordance between cytogenetics and ChromoSeq was not complete with notable deficiencies in detecting subclonal variants and whole chromosome gains or losses (see Table S3 in ref. 4). A more recent multi-center AML WGS study lead by the Hourigan lab demonstrated a similarly high concordance rate with clinical standard-of-care testing, identifying 93% of all prognostic and predictive biomarkers (7). The authors suggest the majority of remaining 7% of biomarkers not identified by WGS were present below the computed limit of detection (LOD) for the assay. The median depth-of-coverage in the Hourigan lab study was 117X, close to the 140X coverage recommended to identify small variants at a >5% VAF (10). At the same 140X depth-of-coverage, the analytical detection rate of AML-related SVs was 89.5% and CNAs 92.5% (10), though there is no accounting of the VAF of the SVs and CNAs in the samples used to derive this detection rate.

GPM (11) and related Hi-C (12–15) based approaches represent a newer generation of SV and CNA detection methods. GPM and Hi-C methods rely on comparable underlying chemistry but differ in the analytic approach. Previous studies have demonstrated that GPM is a reliable method for SV and CNA detection in AML (5, 16) and other hematological malignancies (16, 17). Using current analytical parameters (5, 7) GPM data more closely reflects the current standard of care, identifying more variants in common with cytogenetics than WGS (Figure 2B). Evidence from this study shows that reducing the stringency of WGS filters identifies many additional variants identified by GPM and cytogenetics, but at the cost of variant calling specificity, impacting the cost and turnaround time for clinical reporting. ELN2022 risk stratification based on GPM and WGS findings of the cases studied differ from the stratification based on cytogenetics findings in only 2 cases (4%), and both cases are concordant among the NGS-based methods. Like WGS, GPM does identify cytogenetically cryptic variants including fusions involving *NUP98*, which are known to be associated with adverse outcomes (18), though not currently considered as a specified risk variant by ELN. Although the GPM LOD for SVs has been observed around 5-7% VAF in published data (11, 16), a t(10;17)(p10;p10)[5/20] was only initially missed by the GPM bioinformatics pipeline and found after manual inspection. This type of whole-arm translocation is likely impossible to detect by short-read WGS, where breakpoints often reside in repetitive pericentromeric regions. GPM, by contrast, uses a cloud of read pairs spanning a breakpoint, making it possible to detect Robertsonian translocations (11).

WGS and GPM are less sensitive to sidelines and numerical changes than karyotype analysis. The clinical impact of this lower sensitivity requires a larger study to evaluate. In the case of ChromoSeq, the improved detection of cytogenetically cryptic rearrangements outweighed the reduced sensitivity to sidelines and numerical changes in copy number, leading to an overall more accurate assessment of high-risk patients (4).

The impact of sub-microscopic (<7 Mbp) SVs/CNAs on patient risk was not evaluated in this study. Both WGS and GPM can detect sub-microscopic variants that would require CGAT to detect. Though CGAT is part of diagnostic workflows at some institutions, it is far from universally applied, and thus is unlikely to appear in patient risk assessment algorithms. CGAT, WGS, and GPM are also very capable of detecting cnLOH, a common mechanism that leads to homozygosity of deleterious mutations, notably including the FLT3-ITD mutation through 13q cnLOH (19), which has been shown to associate with an adverse outcome (20). As the goal of this study is to perform a direct head-to-head comparison between the platforms, sub-microscopic variants were not included in the comparison analysis.

An important consideration in the implementation of a diagnostic technology is the cost associated with performing the test. A recent study evaluated high-depth-of-coverage WGS (90X, roughly 4-5 times the sequencing depth than used in GPM) comparing it with standard-of-care cytogenetics for AML diagnostics using a micro-costing approach (21). WGS costs 30% more than the group’s standard-of-care approach, largely driven by the cost of sequencing consumables which comprises 73% of the estimated cost. GPM’s significantly lower depth-of-coverage and thus lower sequencing requirement may help overcome this economic barrier to implementation. WGS at the prescribed 140X depth-of-coverage provides additional information on SNVs, relevant to the stratification of AML per ELN/ICC/WHO (2, 22, 23). To meet this need, GPM would require additional testing, for example small amplicon sequencing panel, run in parallel to address the SNV detection requirements for ELN, adding additional sequencing requirements and cost.

In summary, both GPM and WGS present viable alternatives to evaluate the architecture of AML genomes for diagnostic and prognostic purposes recognized under current clinical guidelines. The additional types of variants identified by these NGS-based platforms afford new opportunities to further refine diagnosis and patient outlook based on mutational profiles.

## Data Availability

All data produced in the present study are available upon reasonable request to the authors.

## Acknowledgments

This work was funded by an NIH/NCI SBIR Phase II award to SME (R44CA278140) and a Clinical Research Cooperative Agreement to JPR as a co-PI (UG1 CA233338-03).

## Author contributions

OST, CCSY, JPR designed the study; OST, LB performed experiments; OST, DWW, MM, SME, MF analyzed the results; OST, SME drafted the manuscript, all authors revised the manuscript.

## Data Availability

Primary sequence data is available upon request.

